# Assessing the incremental value of predictive information for chronic disease screening: A multinational study across ten outcomes

**DOI:** 10.64898/2026.12.01.26369456

**Authors:** Arthur Moreira Costa, Iris Badezet-Delory

## Abstract

Improving the accessibility of chronic disease screening requires identifying which predictors provide enough additional predictive information to justify their collection. In this study, we explore the incremental value of readily available predictors across ten prevalent disease outcomes with national survey data from 129,009 adults in the United States, Korea, and Brazil/ Across four independent temporal and international test cohorts, incorporating sex, current smoking habits, and body mass index (BMI) alongside age into a logistic regression framework increased the mean area under the receiver operating characteristic curve (AUC) from 0.735 (95% CI 0.731–0.738), to 0.756 (0.753–0.759). Exploratory comparisons assessed added predictors, local updating, and retrospective case-finding for four objectively measured conditions. The inclusion of seven additional blood markers added little to mean AUC, although their contributions varied across diseases. Local recalibration recovered 84.6% and 95.0% in mean Brier score achieved by full local training in Korea and Brazil. We further assess the implications of these findings for screening by retrospectively evaluating the detection of previously undiagnosed conditions at fixed testing capacities. Relative to an age/BMI screening rule, the four-input model found an additional 2,442 (95% CI 1,181–3,703) and 2,253 (1,129–3,378) additional cases of HbA1c-defined prediabetes or diabetes per 100,000 adults without either prior diagnosis in the two US test cohorts (respectively 2017-2018 and 2021-2023). Continuous age/BMI models found similar numbers while combining four disease scores did not clearly improve case finding relative to age alone. Our findings suggest that improvement in screening yield and probability estimation may be achieved through better use of existing information, without necessarily increasing the number of measurements collected. These results reflect retrospective case-finding, not demonstrated improvements in clinical outcomes.

**Author Summary:** Identifying individuals who may benefit from further testing is an important step in screening for chronic disease. However, collecting the information needed to make these decisions can require time, resources, and access to medical equipment. We asked how much information is needed to identify individuals who may have a chronic disease and whether collecting additional information improves screening. Using national health surveys from the United States, Korea, and Brazil, we compared contribution of the same four inputs (age, sex, current smoking, and body mass index) to the prediction of ten chronic disease outcomes. Although additional blood measurements improved prediction for some conditions, their average contribution was relatively small. We also found that adjusting predicted probabilities with local population data recovered most of the improvement in probability estimates obtained by developing new models. Looking at diabetes specifically, we found that using age and body mass index as continuous measurements identified more individuals with previously unrecognized prediabetes or diabetes when the same number of people were selected for testing The study shows where collecting more information helps, where a simpler model is enough, and when a model needs local adjustment. Further studies are needed to determine whether these improvements translate into better health outcomes

## Introduction

Improving the accessibility of chronic disease screening has important implications for the allocation of healthcare resources and the identification of individuals who may benefit from further diagnostic testing. Digital screening tools typically and increasingly rely on questionnaires, routine measurements, and automated analysis to identify people who may benefit from further testing. While incorporating additional predictors may improve prediction, it also adds time, cost, and dependence on equipment and staff. The growing number of prediction models has not produced a comparable body of evidence for their routine use. Notably, Collins and colleagues identified weak evaluation and unclear links to clinical decisions as persistent barriers [1]. Understanding the extent to which additional predictive information improves screening decisions is thus particularly important when developing tools intended for use in settings with limited resources.

The use of readily available, nonlaboratory predictors for disease-specific risk assessment is well established. The Finnish Diabetes Risk Score (FINDRISC), for instance, demonstrated the utility of questionnaire-based and anthropometric measures to predict future type 2 diabetes [2]. Similarly, Bang and colleagues developed an undiagnosed-diabetes score in NHANES and tested it in a later NHANES survey and two community cohorts, comparing it with existing screening recommendations [3]. The predictive value of nonlaboratory information has also been demonstrated for cardiovascular disease, for which Gaziano and colleagues obtained similar cardiovascular discrimination when BMI replaced cholesterol in a nonlaboratory model [4]. These studies established that simple inputs can carry useful predictive information. However, they leave open how much information is needed across diseases and whether added discrimination improves testing decisions.

Recent studies on the implementation of digital screening tools further illustrate the distinction between improvements in predictive performance and their implication for clinical practice. In a randomized trial conducted among pregnant and postpartum women in Nigeria, Adedinsewo and colleagues found that artificial intelligence-guided screening with a digital stethoscope increased detection of left ventricular systolic dysfunction [5]. However, in a review of 86 randomized controlled trials evaluating artificial intelligence in clinical practice, Han and colleagues found that positive primary outcomes predominantly concerned diagnostic performance or yield, with more variable evidence regarding improvements in operational efficiency [6]. These findings highlight the importance of distinguishing improvements in disease detection from improvements in clinical outcomes when evaluating the potential utility of digital screening tools.

An improvement in disease discrimination, as measured by AUC, does not establish how many additional cases a model finds at a given testing capacity, which patients it misses, or whether its probabilities transfer to another population. Recent guidance on the evaluation of clinical prediction models has thus emphasized the importance of assessing calibration and the consequences of decisions alongside common measures of discrimination [7]. The choice of comparator is therefore central: a more informative representation of existing predictors rather than the contribution of additional measurements.

Previous studies have extended disease prediction to multiple diseases, including the prediction of incident diseases using routinely collected health data by McCracken and colleagues and the development of the Chronic Disease Population Risk Tool (CDPoRT) to estimate the incidence of a first major chronic disease over a ten-year period [8, 9]. Our earlier work examined prevalent diabetes, chronic kidney disease (CKD), and cardiovascular disease prediction using overlapping US surveys and KNHANES 2015 [10]. Here, we extend this investigation to ten prevalent disease outcomes across three countries, with an emphasis on distinguishing three potential sources of improvement in predictive performance: the incorporation of additional predictors, the modeling of existing predictors, and the adaptation of predicted probabilities to different populations. Specifically, we examine the incremental predictive value of readily available demographic, behavioral, anthropometric, and laboratory information, as well as the extent to which local recalibration can recover improvements in probability estimation obtained through full local model training. For four conditions for which objective measurements are available, we also assess whether improvements in discrimination translate into greater retrospective case-finding at fixed testing capacity. Our results identify circumstances in which additional measurements provide useful predictive information and others in which comparable screening yields can be obtained through better use of existing predictors.

## Results

### Study population

A total of 129,009 adults were included across the six primary development, calibration, and test cohorts (Fig 1). Model development and initial calibration were conducted using successive NHANES surveys, while predictive performance was evaluated in two independent US test cohorts and external cohorts from Korea and Brazil. To explore the extent to which model performance could be improved through local recalibration or training, we additionally considered 11,925 adults from KNHANES 2013–2014 and 57,962 from the 2013 Pesquisa Nacional de Saúde (PNS). These two cohorts were excluded from the primary study population of 129,009 adults. Nine of the ten disease outcomes were available in the Brazilian surveys, for which thyroid disease could not be evaluated. Cohort characteristics and disease-specific sample sizes are provided in Tables S2 and S3, respectively.

**Fig 1.**
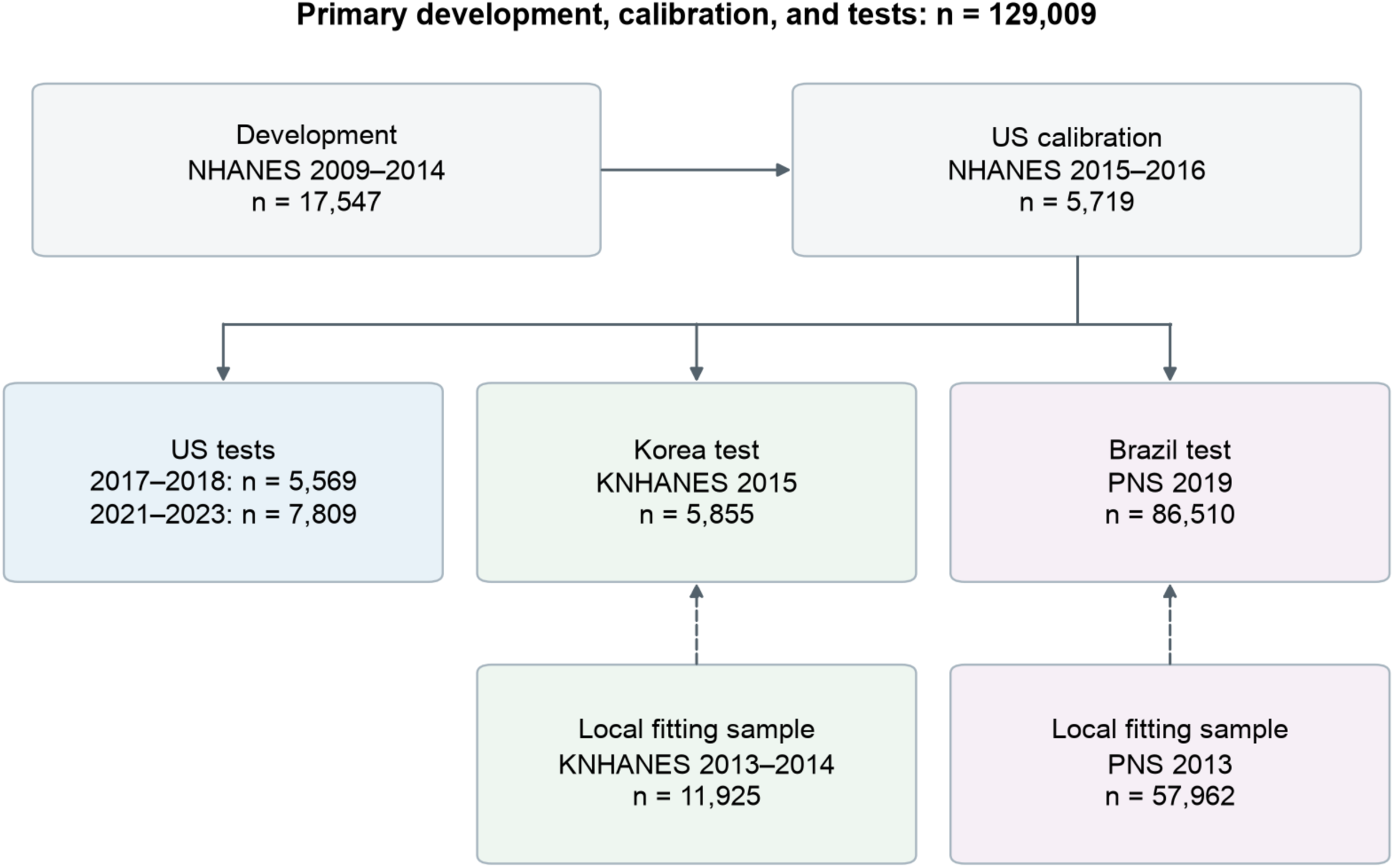
Study design across three countries. Solid arrows show development, US calibration, and independent tests. Dashed arrows show separate local calibration or training analyses. Local fitting samples are excluded from the primary total. Brazil provides nine outcomes.

### Model and predictor selection

We first look at the extent to which model complexity and predictor selection influenced disease discrimination. Given the comparable performance of logistic regression and tree models, logistic regression was chosen for its simplicity (Table S4). Of the nonlaboratory predictors considered, five inputs were available in all three countries: age, sex, current smoking, physical activity, and BMI. An analysis of permutation importance showed that physical activity contributed to only 1.8% of average permutation importance and was thus excluded using the exploratory importance threshold of 2% (Fig S1).

To assess the sensitivity of model performance to the choice of this threshold, we conducted a related feature selection analysis within a five-fold cross-validation framework. Mean AUC decreased from 0.786 at importance cutoffs of 0%–1% to 0.785 at 2%, and 0.784 at 3% (Fig S1). Accounting for differences in the probability of outcome observation through inverse-probability weighting also had little influence on development performance, with mean AUC decreasing from 0.7837 to 0.7836. The final models were therefore fitted without such weights.

The resulting final model contains ten logistic regressions with a common set of four predictors and shared preprocessing procedures. Model coefficients were estimated independently for each disease, without explicitly accounting for correlations between diseases.

### Temporal and international validation

Across the four independent test cohorts, the four-predictor framework achieved a mean AUC of 0.756 (95% CI 0.753–0.759), compared with 0.735 (0.731-0.738) when considering age alone (Table 1; Fig 2). Adding sex, current smoking, and BMI alongside yielded a mean improvement of 0.021 (95% CI. 0.020-0.023) with substantial variability in the contributions of these predictors across diseases and populations (Fig 2; Table S8). In the 2021-2023 US test cohort, for instance, the largest improvement relative to age alone were observed for chronic obstructive pulmonary disease (COPD), thyroid disease, and diabetes, whereas little improvement was observed for hypercholesterolemia or cancer (Fig 2D). Given differences in the definition of COPD across surveys, we additionally evaluated model performance after excluding this outcome. The resulting mean improvement relative to age alone was comparable to that obtained across all outcomes (0.019; 95% CI: 0.017-0.020; Table S7). Using the disease-specific thresholds determined in the NHANES 2015-2016 calibration cohort, mean sensitivity, positive predictive value (PPV), and negative predictive value (NPV) in the Korean test cohort were 75%, 66%, 21%, and 95% respectively.

**Fig 2.**
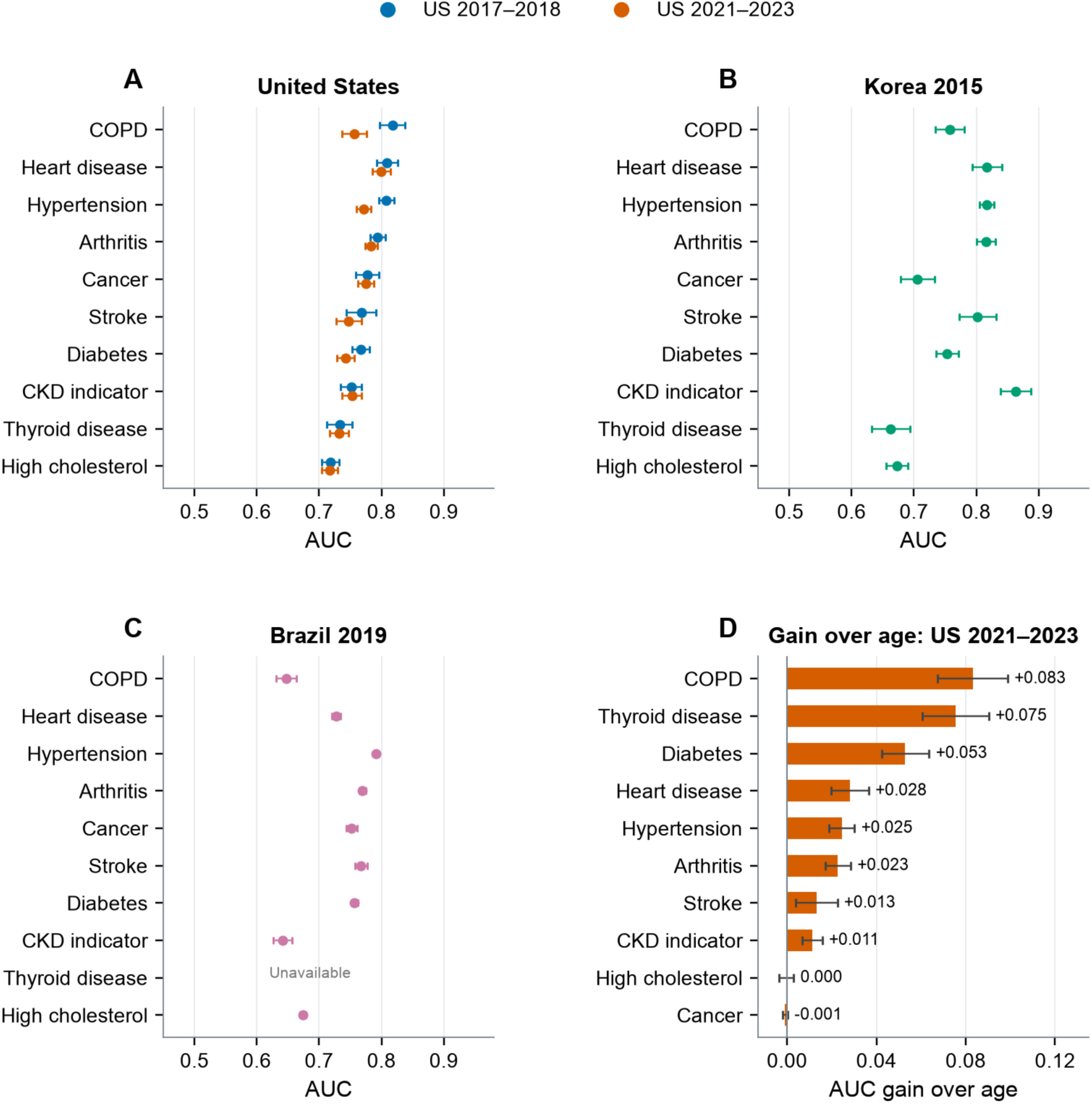
Discrimination and gain over age. A–C, Four-input AUCs, ordered by US 2017–2018 performance. D, Paired AUC gains over age alone in US 2021–2023, ranked by gain. Estimates are unweighted; error bars are 95% DeLong intervals. Paired results for all cohorts are in Table S8.

**Table 1.** Model performance in four test cohorts. Unweighted means across ten outcomes (nine in Brazil). AUC intervals use participant bootstrap resampling. The overall mean gives the four selected cohorts equal weight. Brier and ECE use frozen US calibration. The Brier reference is p(1 − p), using test prevalence. Disease-specific calibration results are in Table S6.

| **Test cohort** | **Mean AUC (95% CI)** | **Age AUC (95% CI)** | **Brier** | **Reference Brier** | **ECE** |
|---|---|---|---|---|---|
| US 2017–18 | 0.774 (0.768–0.781) | 0.749 (0.741–0.757) | 0.119 | 0.142 | 0.019 |
| US 2021–23 | 0.758 (0.752–0.764) | 0.727 (0.720–0.733) | 0.127 | 0.148 | 0.029 |
| Korea 2015 | 0.767 (0.759–0.775) | 0.744 (0.736–0.753) | 0.091 | 0.091 | 0.077 |
| Brazil 2019 | 0.725 (0.722–0.729) | 0.719 (0.716–0.722) | 0.078 | 0.070 | 0.081 |

To further quantify the extent to which disease discrimination could be improved through the collection of additional information, we evaluated the contribution of physical activity, additional survey and anthropometric variables, and seven blood markers to the four-predictor framework (Fig 3). The inclusion of seven blood markers increased mean AUC by 0.010 (95% CI 0.009–0.012) and 0.008 (0.006–0.009) in the two US test cohorts, respectively, and 0.011 (0.008–0.015) in the Korean test cohort. The Korean CKD gain was about 0.06 (Fig 3B). We sought to understand whether the cause of these modest mean improvements was related to the imputation of missing laboratory measurements; we repeated the evaluation among individuals for whom all seven blood markers were available, retaining the previously fitted models. The resulting improvements with all seven markers observed were 0.013 (95% CI 0.010–0.016) in the 2017–2018 US, 0.014 (95% CI 0.011– 0.016) in the 2021–2023 US, and 0.012 (95% CI 0.009–0.015) in the 2015 Korean test cohorts (Table S4). This restriction to participants with complete laboratory measurements had somewhat larger mean improvements in disease discrimination.

**Fig 3.**
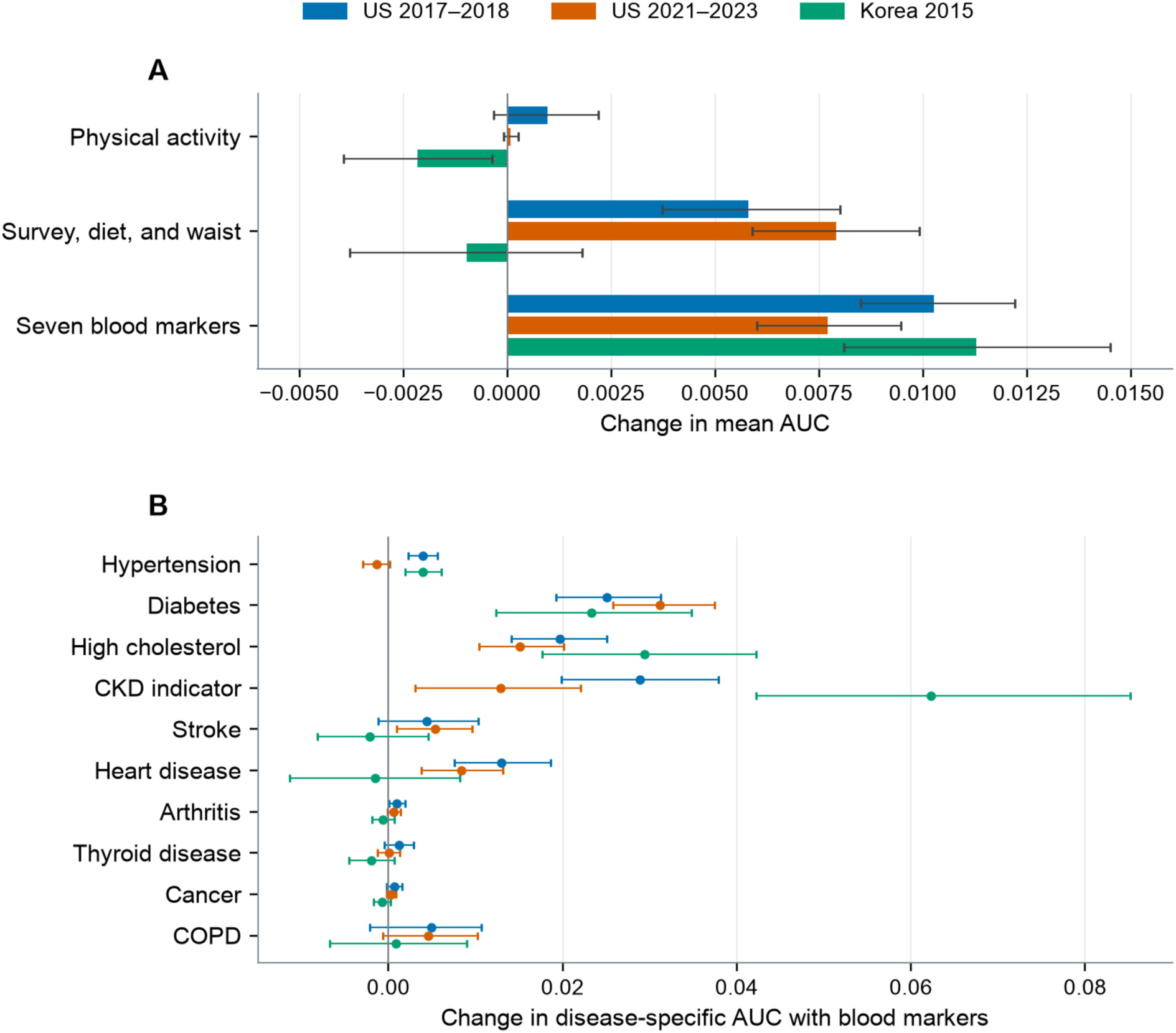
What additional measurements contribute. A, Change in mean AUC after adding measurements. B, Disease-specific change after adding HDL cholesterol, triglycerides, AST, ALT, blood urea nitrogen, white blood cell count, and platelets. Positive values favor the expanded model. Error bars are paired-bootstrap 95% intervals. The panel excludes glucose, HbA1c, creatinine, albuminuria, and total cholesterol because those measurements define outcomes.

### International transferability and local recalibration

While the models retained discriminatory ability when applied to the Korean and Brazilian cohorts, their ability to estimate absolute disease probabilities was more sensitive to the population considered. Mean calibration slopes in the 2017-2018 and 2021-2023 US test cohorts were 0.991 and 0.968, respectively. Similar improvements were also observed in expected calibration error (ECE), which decreased from 0.081 to 0.013 in Brazil and from 0.077 to 0.021 in Korea (Fig 4; Table S6). Comparing local recalibration with full model training using earlier surveys from the respective countries allowed us to determine the sensitivity of these improvements to model coefficient estimates. Prior to local recalibration, mean Brier scores were comparable to those obtained using test-cohort disease prevalence alone in Korea (0.091 versus 0.091) and exceeded this reference in Brazil (0.078 versus 0.070). Local recalibration reduced mean Brier scores by 0.0111 (95% CI: 0.0103-0.0121) in Korea and 0.0152 (0.0149-0.0155) in Brazil, accounting for 84.6% and 95.0% of the reductions obtained with full local training, respectively. Re-estimating the model coefficients locally yielded further reductions of 0.0020 (95% CI: 0.0016-0.0025) and 0.0008 (0.0007-0.0009), respectively (Table S4). Full local training also increased mean AUS from 0.767 to 0.779 in Korea and from 0.725 to 0.734 in Brazil. Thus, although local training yielded additional improvements in both discrimination and probability estimation, most of the observed reduction in probability error was recovered through recalibration alone.

**Fig 4.**
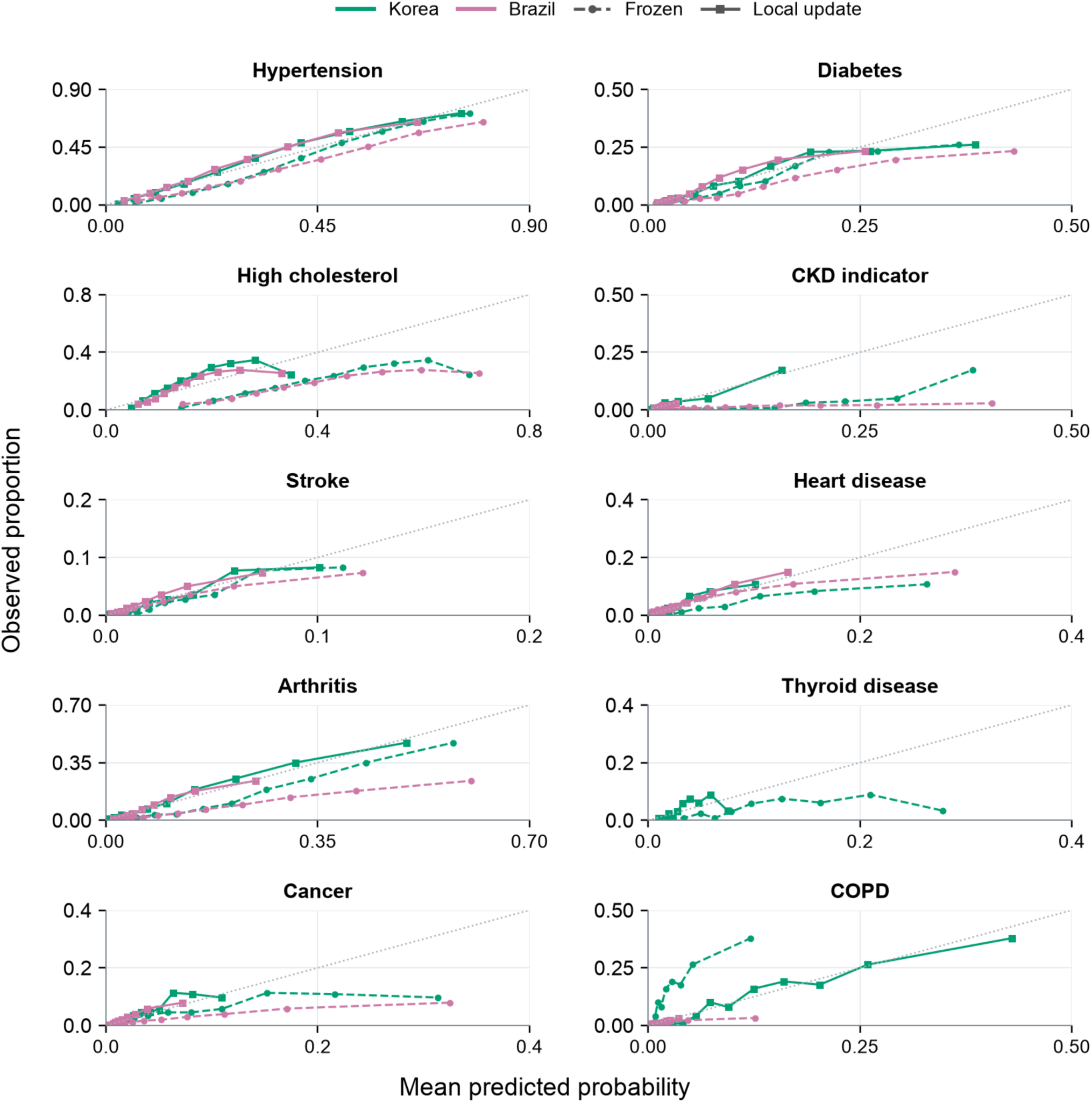
Calibration before and after local updating. Observed and predicted probabilities by decile in the same test participants. Dashed curves use frozen US calibration; solid curves use the earlier Korean or Brazilian survey for updating. The dotted diagonal marks ideal calibration. Axes share a scale within each disease and vary between diseases. Mean Brier scores fell from 0.0911 to 0.0800 in Korea and from 0.0783 to 0.0631 in Brazil. US curves are in Fig S4; disease-specific scores and calibration parameters are in Table S6.

### Retrospective identification of undiagnosed disease

Having assessed model performance across the ten prevalent disease outcomes, we subsequently questioned the extent to which the models could identify individuals with previously undiagnosed conditions. To address this question, we restricted our analysis restricted to four conditions for which objective measurements were available: hypertension, diabetes, hypercholesterolemia, and kidney abnormalities. Among individuals without a prior diagnosis of the corresponding condition, the four-predictor models achieved mean sensitivity, specificity, and PPV of 69.6% (95% CI: 66.2–73.0), 60.8% (59.0–62.6), and 14.5% (13.6–15.4), respectively, across the two US test cohorts (Fig 5A–B; Table 2). To address the other question of whether combining disease-specific predictions improved the identification of individuals who may benefit from further testing, we evaluated an aggregate score obtained by averaging the four disease-specific model outputs. At a referral capacity of 20%, this approach identified 7,907 and 7,343 individuals with at least one of the four measured conditions per 100,000 eligible adults in the 2017–2018 and 2021–2023 US test cohorts, respectively. Relative to ranking individuals by age alone, these estimates corresponded to differences of −554 (95% CI: −2,171 to 1,063) and 87 (−396 to 570) cases per 100,000 adults, respectively (Fig S5; Table S9). The aggregate score therefore did not yield a clear improvement over age alone in either test cohort. The contribution of the additional predictors nevertheless varied when referral was evaluated separately for each condition (Table 3). In particular, the four-predictor model identified an additional 348 (95% CI: 77–619) and 347 (30–665) HbA1c-defined diabetes cases per 100,000 eligible adults relative to age alone in the two US cohorts, respectively.

**Fig 5.**
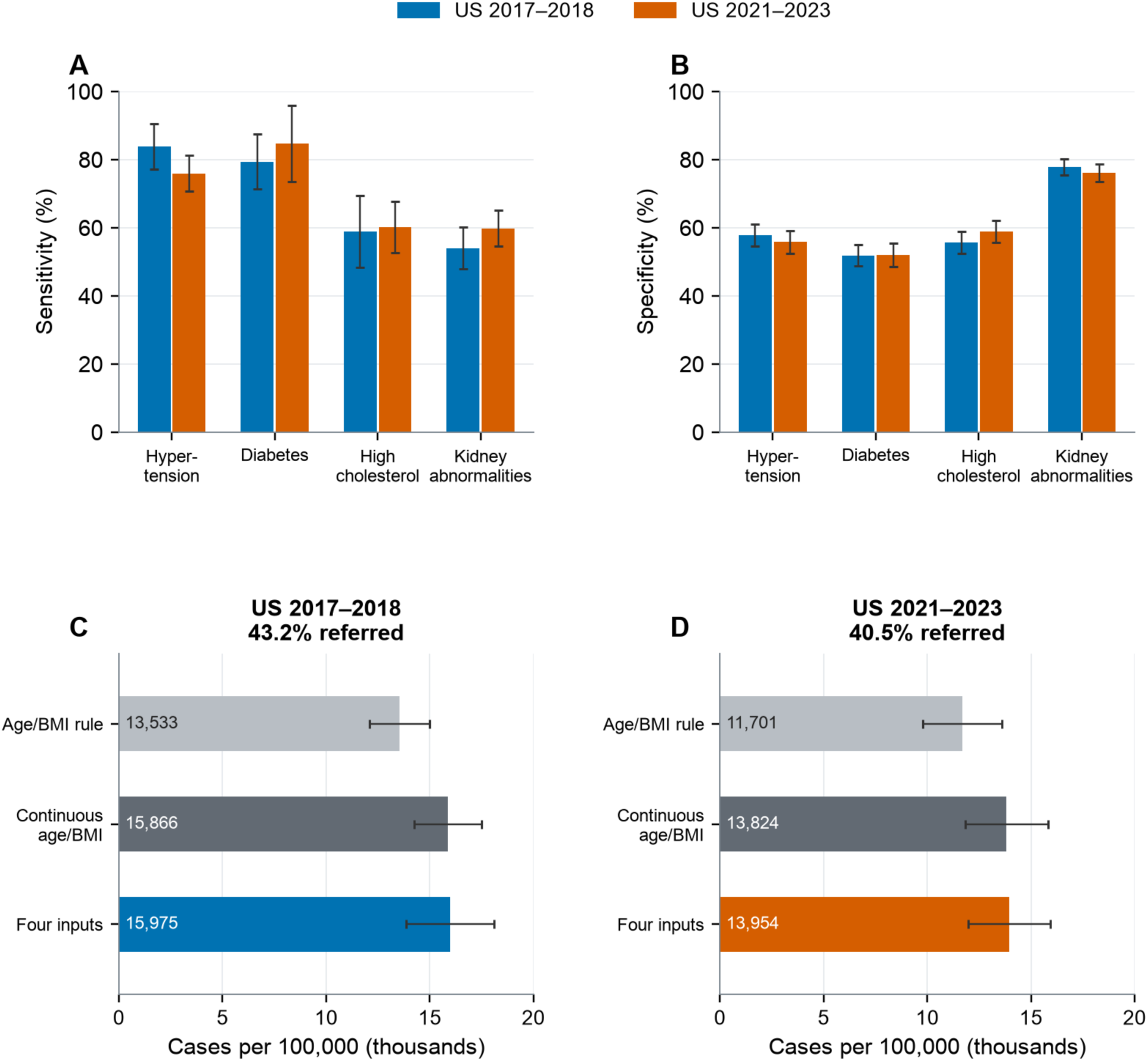
Case-finding and prediabetes/diabetes referral. A and B, Sensitivity and specificity for four conditions at calibration-selected cutoffs. C and D, HbA1c-defined prediabetes or diabetes cases found in adults without either prior diagnosis. All three methods refer the same weighted fraction, set by the rule (age 35–70, BMI ≥25). The age/BMI model uses continuous predictors. Error bars are 95% Fay BRR intervals. Blood outcomes use phlebotomy weights in 2021–2023 and examination weights in 2017–2018. Diabetes-only and fasting comparisons are in Table S9; aggregate referral is in Fig S5.

**Table 2.**
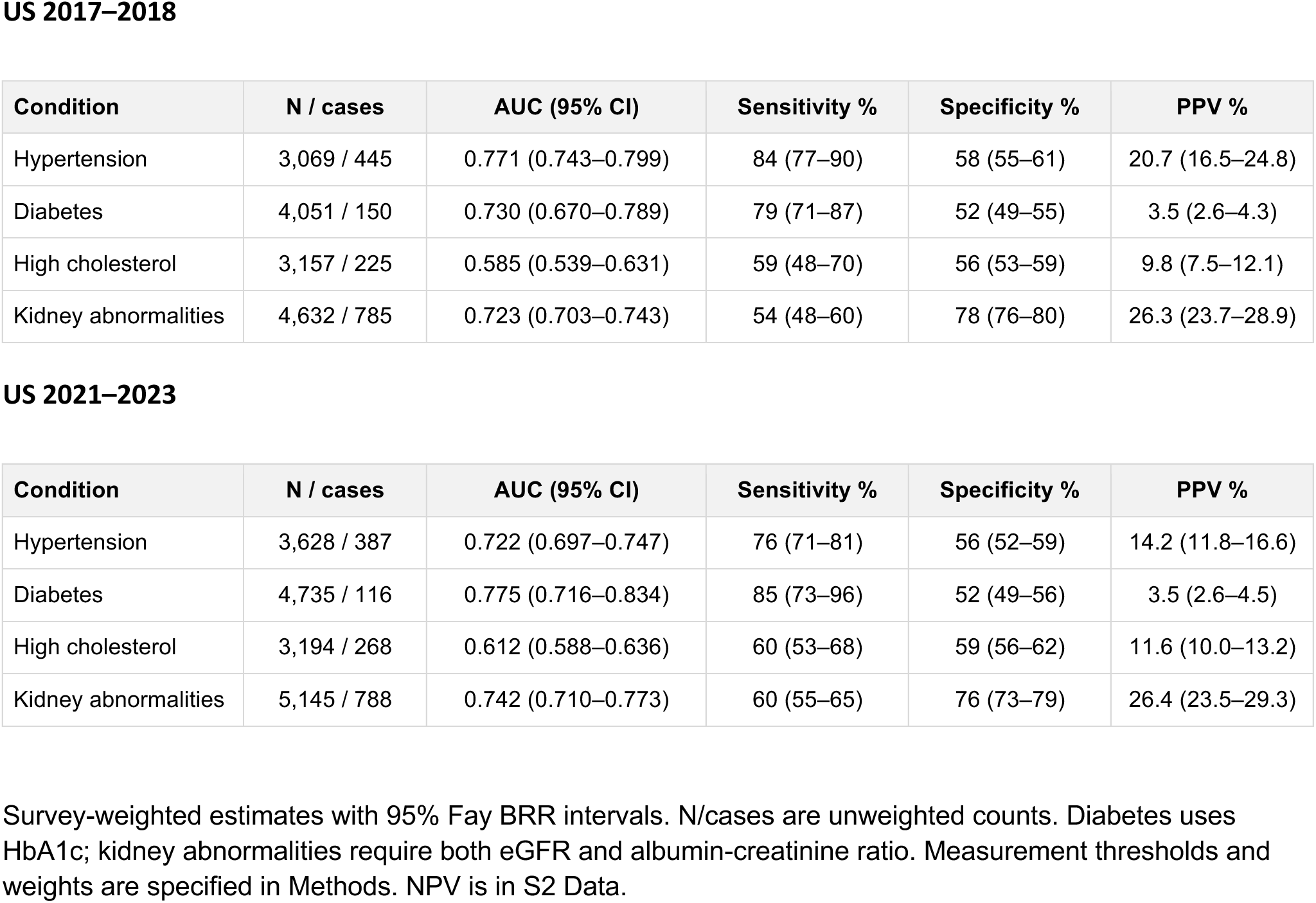
Screening performance in adults without a prior diagnosis. Survey-weighted estimates with 95% Fay BRR intervals. N/cases are unweighted counts. Diabetes uses HbA1c; kidney abnormalities require both eGFR and albumin-creatinine ratio. Measurement thresholds and weights are specified in Methods. NPV is in S2 Data.

**Table 3.** Disease-specific referral yield at 20% capacity. Cases per 100,000 adults without the corresponding diagnosis. Positive differences favor four inputs; 95% intervals use paired Fay BRR. Measurement and weight definitions match Table 2.

| **Cohort** | **Condition** | **Four inputs** | **Age alone** | **Difference (95% CI)** |
|---|---|---|---|---|
| US 2017–18 | Hypertension | 5,233 | 5,477 | -244 (-986–498) |
| US 2017–18 | Diabetes | 986 | 638 | 348 (77–619) |
| US 2017–18 | High cholesterol | 1,582 | 1,897 | -315 (-844–214) |
| US 2017–18 | Kidney abnormalities | 6,000 | 6,145 | -145 (-566–275) |
| US 2021–23 | Hypertension | 3,780 | 3,838 | -58 (-574–457) |
| US 2021–23 | Diabetes | 1,033 | 685 | 347 (30–665) |
| US 2021–23 | High cholesterol | 1,928 | 2,138 | -210 (-562–142) |
| US 2021–23 | Kidney abnormalities | 6,303 | 6,076 | 227 (-50–505) |

Given the additional predictive value observed for diabetes, we investigated its implications for screening in greater detail. The availability of glycated hemoglobin (HbA1c) and fasting glucose measurements in NHANES, alongside the information required to reproduce an age- and BMI-based screening rule and adapt an established diabetes risk score, allowed us to compare the model with existing approaches to the identification of undiagnosed diabetes. We first considered a screening rule selecting adults aged 35-70 years with a BMI of at least 25 kg/m2. This rule corresponded to referral capacities of 43.2% and 40.5% in the 2017-2018 and 2021-2023 US test cohorts. At the same referral capacities, the four-predictor model identified an additional 2,442 (95% CI: 1,181– 3,703) and 2,253 (1,129–3,378) cases of HbA1c-defined prediabetes or diabetes per 100,000 adults without a prior diagnosis of either condition in the two cohorts, respectively (Fig 5C–D; Table S9). To distinguish improvements attributable to the incorporation of additional predictors from those associated with the representation of age and BMI, we subsequently compared the four-predictor model with a logistic regression model incorporating only age and BMI as continuous predictors. The two fitted models yielded comparable numbers of detected cases in both test cohorts. Specifically, the numbers needed to test to identify one case were 2.71 and 2.91 for the four-predictor model and 2.72 and 2.93 for the continuous age/BMI model, compared with 3.19 and 3.47 for the threshold-based screening rule (Table S9). When restricting the outcome to undiagnosed diabetes, improvements relative to the screening rule were less consistent across the HbA1c and combined HbA1c/fasting glucose definitions (Table S9). Comparable results were obtained when applying a lower BMI threshold to Asian adults. Furthermore, both fitted models shifted referrals toward individuals aged 60 years or older relative to the screening rule, resulting in differences in sensitivity across age groups (Table S9). Additional comparisons by sex and race/ethnicity are provided in S2 Data.

Finally, we compared the performance of the four-predictor model with that of the adapted Bang diabetes risk score in the 2017–2018 US test cohort. Both approaches achieved an AUC of 0.730 for HbA1c-defined diabetes. At equivalent referral capacities, the four-predictor model identified 16 fewer cases per 100,000 eligible adults (95% CI for the difference: −162 to 130), while the corresponding difference in the fasting sample was −139 cases per 100,000 (−625 to 348; Table S9). Neither comparison established a clear improvement over the adapted risk score.

### Sensitivity and subgroup analyses

For sensitivity of disease discrimination to the definitions of the prevalent outcomes, we repeated the evaluation with self-reported diagnosis histories alone in the US test cohorts. The resulting mean AUCs were 0.770 and 755, compared with 0.774 and 0.758 using the primary outcome definitions, respectively, Given the potential implications of anthropometric measurements for the accessibility of screening tools, we further investigated the sensitivity of model performance to the use of self-reported rather than measured BMI. Substituting BMI derived from self-reported height and weight, without refitting the models, resulted in changes in mean AUC of +0.0007 (95% CI: +0.0001 to +0.0013) and +0.0002 (−0.0005 to +0.0009) in the two US test cohorts, respectively (Table S7). Table S4 reports the spline and interaction models there were also used for comparison. Survey-weighted, complete-case, and race/ethnicity analyses are in Table S7. Mean AUCs were also generally lower within narrower age groups than in the overall study populations (Fig S3), consistent with the substantial contribution of age to overall disease discrimination.

## Discussion

Across ten prevalent diseases and three countries, we found that the value of additional information depended on both the disease considered and the adaptation of predictive models to different populations. While incorporating additional blood markers added little to average discrimination, local recalibration recovered most of the reduction in probability error from full local training. Furthermore, improvements in discrimination did not consistently improve retrospective case-findings. For diabetes, much of the improvement relative to a threshold-based screening rule could be attributed to the continuous representation of age and BMI rather than the incorporation of additional predictors.

Previous studies have demonstrated the predictive value of readily available nonlaboratory information for individual chronic diseases. FINDRISC and the Bang diabetes risk score established the utility of readily collected information for diabetes assessment, and Gaziano and colleagues showed that cardiovascular discrimination could be retained without cholesterol testing [2, 3, 4]. Our study extends these investigations by assessing the incremental contribution of different sources of predictive information within a common framework across multiple diseases, populations, and screening decisions. Although the inclusion of seven blood markers yielded relatively modest improvements in mean AUC, their contribution was not uniform across outcomes, with greater improvements observed for diabetes and kidney abnormalities. It is important to note that measurements directly involved in the definition of the disease outcomes were excluded from the additional predictor sets. These comparisons therefore inform the contribution of laboratory measurements as predictors rather than their utility as diagnostic tests. Our findings do not establish a universally optimal set of predictors but instead highlight the importance of considering disease-specific gains when evaluating the utility of additional measurements.

The diabetes comparisons show why the benchmark matters. At a referral capacity of 20%, incorporating sex, current smoking, and BMI alongside age increased the number of HbA1c-defined diabetes cases identified in both US test cohorts. They also found more people with prediabetes or diabetes than the age/BMI screening rule when both methods referred the same number. A model using only continuous age and BMI found similar numbers to the four-input model. Thus much of the gain over the rule came from how age and BMI were used, with no clear further gain from sex and smoking. The adapted Bang score also gave similar diabetes results in 2017–2018, which supports testing simpler input sets without establishing equivalence to the original score. It should also be noted that the combined prediabetes and diabetes analysis relied on a model originally trained to predict prevalent diabetes, without additional fitting. Moreover, the greater overall yield obtained using the fitted models was accompanied by a redistribution of referrals toward older individuals, with fewer younger cases identified than under the threshold-based screening rule (Table S9). Improvements in aggregate case-finding should thus be considered alongside their implications for the distribution of screening opportunities across demographic groups.

Our results also highlight the distinction between the transferability of disease discrimination and that of absolute probability estimates across populations. Although the US-developed models retained discriminatory ability when applied to the Korean and Brazilian cohorts, their probability estimates exhibited greater deviations from observed outcome frequencies. Local recalibration, an established approach to updating predictive models [11, 12], substantially reduced these deviations while preserving the original ranking of individuals. In both countries, most of the reduction in mean Brier score obtained through full local training could be recovered through recalibration alone, although re-estimating the model coefficients yielded additional improvements. These findings suggest that recalibration may constitute a useful first step when adapting an existing prediction model to a new population, before considering the need for full local model training.

However, the interpretation of these results is complicated by differences in outcome ascertainment across the surveys. In particular, the Brazilian outcomes were based on self-reported physician diagnoses, which may also reflect differences in access to healthcare and the likelihood of receiving a diagnosis. The influence of population differences on model performance cannot therefore be fully disentangled from differences in the definitions and ascertainment of the disease outcomes. Consequently, improved calibration to recorded diagnoses does not necessarily imply improved estimation of underlying disease prevalence.

Several limitations should be considered when interpreting the implications of these findings for chronic disease screening. First, the cross-sectional nature of the survey data restricts the analysis to the prediction of prevalent disease rather than future disease incidence. While disease discrimination was evaluated across ten outcomes, retrospective case-finding could only be assessed for the four conditions for which objective measurements were available. Furthermore, measurements obtained at a single examination may identify abnormalities indicative of disease without establishing a definitive clinical diagnosis.

Second, age accounted for a substantial proportion of overall disease discrimination, as further illustrated by the lower AUCs obtained within narrower age groups (Fig S3). The evaluation of discriminatory performance across demographic groups does not, in itself, establish the equity of model-based screening. Such an assessment would require consideration of differences in referral rates, missed cases, and subsequent access to diagnostic testing and treatment. The interpretation of kidney-related predictions also warrants particular caution, given that age and sex are incorporated into the equation used to estimate glomerular filtration rate. Age alone performed comparably to the four-predictor model in identifying individuals with reduced estimated glomerular filtration rate, whereas both approaches exhibited weaker discrimination for albuminuria. Finally, the additional analyses examining predictor contributions, model updating, and retrospective screening were designed after the results of the original test evaluations were known and should therefore be considered exploratory. The confidence intervals reported in this study were conditional on the fitted models and selected calibration thresholds and did not account for uncertainty associated with model development and selection. Moreover, uncertainty estimates for the primary international comparisons were obtained through participant-level resampling rather than through procedures accounting for the complete survey sampling designs.

Further work is needed to determine whether improvements in retrospective case-finding translate into improvements in clinical practice. In particular, prospective comparisons between simple fitted models and existing screening approaches should consider realistic testing capacities, the distribution of missed cases and false-positive referrals, access to follow-up care, and the costs associated with collecting predictors and conducting diagnostic tests. For conditions such as hypertension, for which routine blood pressure measurements already provide an established screening approach [13], the potential advantages of model-based referral should also be evaluated relative to direct measurement. Although the present study considers the number of individuals referred for testing, it does not establish the cost-effectiveness or clinical benefit of the proposed approaches. By evaluating disease discrimination, probability estimation, and retrospective case-finding within a common framework, this study distinguishes improvements in chronic disease prediction that require additional measurements from those that can be achieved through better use of existing information. Our findings suggest that, in the context of diabetes screening, the continuous representation of readily available predictors can provide greater additional value than the incorporation of new predictors. Similarly, adapting probability estimates to local populations can recover much of the improvement obtained through full local model training. These findings highlight the importance of evaluating the incremental contribution of predictive information relative to simple benchmarks when developing digital screening tools, particularly in settings where measurement and testing resources are limited.

## Materials and Methods

### Study design and data sources

We conducted a cross-sectional analysis of national health survey data from the United States, Korea, and Brazil, including adults aged 20 or older. Data were obtained from National Health and Nutrition Examination Survey (NHANES), the Korea National Health and Nutrition Examination Survey (KNHANES), and the Brazilian Pesquisa Nacional de Saúde (PNS) [14, 15, 16]. To assess both the temporal and international transferability of the models, we considered separate development, calibration, and test cohorts (Fig 1). NHANES 2009–2014 was used for development, 2015–2016 for calibration and cutoff selection, and 2017–2018 and 2021–2023 for testing. External tests used KNHANES 2015 and PNS 2019. Separate calibration updates used KNHANES 2013– 2014 and PNS 2013. The primary model was not refitted for these external tests.

### Brazil validation

To evaluate the applicability of the US-developed models to the Brazilian population, the four primary predictors were harmonized between PNS and NHANES, and the resulting models were applied using the original US calibration parameters. Of the ten disease outcomes considered, nine could be evaluated using PNS, for which outcome definitions were based on self-reported physician diagnoses. Thyroid disease was unavailable. We separately recalibrated locally using PNS 2013 and independently tested in PNS 2019. A sensitivity analysis where we recalibrated in half of PNS 2019 and evaluated ECE in the other half was also done. Detailed predictor and outcome mappings are provided in Table S1.

### Outcomes

We considered ten prevalent disease outcomes were hypertension, diabetes, hypercholesterolemia, a CKD indicator, stroke, heart disease, arthritis, thyroid disease, cancer, and COPD.

In NHANES, hypertension was defined based on a prior diagnosis or measured blood pressure of at least 140/90 mm Hg. Diabetes was defined based on a prior diagnosis, an HbA1c concentration of at least 6.5%, or a fasting glucose concentration of at least 126 mg/dL. Similarly, hypercholesterolemia was defined based on a prior diagnosis or a measured total cholesterol of at least 240 mg/dL. The CKD indicator was defined as an estimated glomerular filtration rate (eGFR) below 60 mL/min/1.73 m² or a urinary albumin-creatinine ratio of at least 30 mg/g. Given that measurements obtained at a single examination do not establish the chronicity required for a clinical diagnosis of CKD [17], we refer to this outcome as a CKD indicator. For the other NHANES outcomes, disease status was determined using self-reported diagnosis histories. Heart disease includes coronary heart disease, angina, myocardial infarction, and heart failure (MCQ160B–E). KNHANES used the closest available definitions and eGFR alone for its kidney endpoint. Estimates of eGFR used the 2021 CKD-EPI equation [18]. Table S1 gives country-specific definitions and PNS mappings. Differences in outcome ascertainment were also present across NHANES survey cycles. Specifically, NHANES COPD used MCQ160O (COPD history) in 2013–2018 and MCQ160P (which encompasses COPD, emphysema, and chronic bronchitis history) in 2021–2023 [19, 20]. To assess the influence of these differences on the overall results, we repeated the summary comparisons after excluding COPD. Additionally, blood pressure measurements were obtained auscultatorily through 2017–2018 and oscillometrically in 2021–2023 [21].

### Candidate predictors and missing data

We initially considered sixteen nonlaboratory predictors. Given the objective of developing a framework applicable across populations and requiring relatively limited measurement resources, candidate predictors for the primary model were restricted to variables that could be harmonized across all three countries without blood tests, scans, or detailed diet interviews. This left five predictors: age, sex, smoking, physical activity, and BMI. Physical activity fell below the 2% exploratory permutation importance threshold and was therefore subsequently excluded. Participants with missing labels were excluded from analyses of the corresponding disease. Missing predictor values were replaced with development medians, which were also used to determine the predictor scaling parameters. These preprocessing parameters were retained when applying the primary models to subsequent cohorts. BMI was measured from measured height and weight in NHANES and KNHANES. To investigate the sensitivity of model performance to the method of anthropometric data collection, we additionally evaluated the US test cohorts using BMI derived from self-reported height and weight, without refitting the models. BMI was missing in 23.5% of NHANES 2021–2023 adults. We used all available survey participants meeting the study inclusion criteria, and no sample size was prespecified. Outcome-specific sample sizes and case counts are reported in Table S3 with confidence intervals showing the precision of estimates, including for rarer diseases.

### Model selection

For model selection, we split NHANES 2009–2014 into a 75% training subset and 25% evaluation subset, balancing the distribution of survey cycle and COPD-label availability across the two subsets. The held-out quarter was used to compare multi-output and disease specific implementations of logistic regression, random forest, XGBoost [22], alongside alternative weighting schemes, five imputation methods, regularization, and predictor sets (Table S4). To assess the potential influence of nonrandom outcome observation, we evaluated an inverse-probability weighting using a logistic model of label availability, with the resulting weights capped at 10. A separate sensitivity analysis with varied case-versus-noncase odds of label observation from 0.25 to 4 was also done. The sensitivity of model performance to the predictor importance threshold was assessed using nested five-fold cross-validation, with feature selection conducted within each training fold and performance evaluated in the held-out fold. It tested importance cutoffs of 0%–5% using normalized macro-AUC permutation loss and four permutations. The final predictor selection procedures instead averaged disease-normalized importance estimates obtained from eight permutations. The nested analysis therefore tested a related selection method.

### Final model and comparators

The final prediction framework consisted of ten logistic regression models with the same standardized inputs and separate coefficients. Models were fitted using the LogisticRegression implementation in scikit-learn [23], with the inverse regularization strength set to C=0.3, the liblinear solver, a maximum of 3,000 iterations, and a random seed of 20260809, and no class weights applied to the primary models. The separate logistic comparators used class balancing, missingness indicators, and disease-specific preprocessing samples. Comparisons with these models therefore reflect preprocessing differences and weighting in addition to differences in model implementation. Table S10 provides all primary coefficients, medians, scaling values, and calibration parameters. S3 Code includes a dependency-free scorer.

### Calibration, thresholds, and performance

For each disease outcome, we fitted logistic recalibration in NHANES 2015–2016 using logits of probabilities as the predictor in the recalibration model. Predicted probabilities were first restricted to [10⁻⁶, 1 − 10⁻⁶] to avoid undefined logit transformations. Local recalibration was performed with the earlier Korean and Brazilian surveys. Primary performance estimates describe the analyzed survey participants without population weighting. Disease-specific AUC comparisons use paired DeLong confidence intervals [24]. For mean performance estimates, uncertainty was characterized using 1,000 participant-level bootstrap resamples, preserving the dependence between disease outcomes within each participant. Overall performance was calculated by assigning equal weight to the four test cohorts. The corresponding confidence intervals are conditional on these selected cohorts and should not be interpreted as estimates of uncertainty across the global population. We assessed probability error with Brier score, using p(1 − p) as the prevalence-only reference, and calibration with intercepts, slopes, ECE, and decile plots. Differences in Brier score between the original US-calibrated, locally recalibrated, and locally trained models were evaluated using paired participant-level bootstrap resampling, holding all three fitted models fixed. Reported confidence intervals were nominal and were not adjusted for multiple comparisons.

### Additional inputs and comparators

To quantify the additional predictive information provided by measurements not included in the primary models, we considered three alternative predictor sets. These consisted of physical activity; energy intake, waist, fat, carbohydrate, income, and fiber; or seven blood markers: HDL cholesterol, triglycerides, AST, ALT, blood urea nitrogen, white blood cell count, and platelets. Laboratory measurements directly involved in the definition of the disease outcomes, including glucose, HbA1c, creatinine or eGFR, albuminuria, and total cholesterol, were excluded from the additional predictor sets to avoid incorporating measurements used to establish the target outcomes. The 0.02 AUC margin was exploratory since selected after model development. To assess the sensitivity of the laboratory predictor comparisons to missing measurements, we additionally evaluated the previously fitted models among participants for whom all seven blood markers were available.

### Additional comparisons

To distinguish the contribution of additional predictors from improvements associated with the representation of existing predictors, we fitted a logistic regression model incorporating only continuous age and BMI. This model was developed using the same population, prevalent diabetes outcome definition, preprocessing procedures, and regularization strength as the primary four-predictor model. The screening-rule benchmark used age 35–70 and BMI ≥25, with a second rule using BMI ≥23 for Asian adults [25]. Known pregnancy was excluded. Earlier screening based on other risk factors and symptoms could not be fully reproduced. We additionally evaluated an adapted implementation of the Bang diabetes risk score [3] in NHANES 2017–2018 using recreational activity as a proxy for its unavailable relative-activity item. Family history was unavailable in 2021–2023, so the comparison could not be conducted for that survey cycle. Scores used age, sex, family history, hypertension history, and the published BMI/waist categories; no missing components were assigned zero. Additional details regarding the implementation of the adapted Bang score, nonlinear predictor representations, and local model training are provided in S1 Appendix.

### Undiagnosed disease and retrospective case-finding

To evaluate the ability of the models to identify individuals with previously undiagnosed conditions, we restricted the case-finding analyses to participants reporting no prior diagnosis of the corresponding disease and for whom the measurements required to establish the outcome were available. Participants with missing or uncertain diagnosis histories were excluded. Diabetes used HbA1c ≥6.5%; the fasting comparison required both HbA1c and glucose and counted either HbA1c ≥6.5% or glucose ≥126 mg/dL. Combined prediabetes/diabetes used HbA1c ≥5.7% or, in the fasting sample, glucose ≥100 mg/dL. The combined endpoint excluded prior prediabetes as well as diabetes and used the diabetes-trained score without refitting. Missing and uncertain histories were excluded. Kidney analyses used eGFR, albumin-creatinine ratio, and their union. Cutoffs maximized Youden’s J in the unweighted NHANES 2015–2016 calibration sample and were held fixed. For the aggregate referral analysis, we considered participants without a prior diagnosis of any of the four conditions and with all measurements required to determine their outcome status. Three referral approaches were compared: ranking individuals according to the mean of the four disease-specific model probabilities, ranking by age alone, and ranking by probabilities obtained from a model fitted directly to the presence of at least one of the four conditions. Comparisons were conducted at equivalent survey-weighted referral capacities, with ties at the referral boundary allocated proportionally to achieve the specified capacity.

### Survey weights and subgroups

We incorporated survey weights into the US case-finding analyses to account for the NHANES sampling design and availability of outcome-specific measurements. We used examination weights (WTMEC2YR) for blood pressure and urinary albuminuria analyses, as well as blood outcomes in the survey cycle before 2021-2023. Phlebotomy weights (WTPH2YR) were applied for 2021–2023 NHANES blood outcomes, and fasting subsample weights (WTSAF2YR) were used for complete fasting analyses [26, 27]. For diabetes case finding, HbA1c-based and complete-fasting reference definitions replaced the mixed-measurement diabetes endpoint used in prevalent disease prediction.

Uncertainty estimates were obtained with Fay’s balanced repeated replication (BRR) method, accounting for NHANES strata and primary sampling units. Sixteen replicates were constructed with Fay coefficient of 0.5, with t-distribution confidence intervals of 15 design degrees of freedom. Paired differences between screening approaches and capacity thresholds corresponding to specified referral capacities were recomputed in each replicate. When calculating the mean performance estimates across diseases, we sought to preserve dependence between outcomes within-person. For estimates combining independent survey cycles, the corresponding variance estimates were combined. Additional weighted primary sensitivity analyses were completed with complete measurement sets among participants using the corresponding subsample weights (Table S7). Complete-case analyses were restricted to participants for whom all four primary predictors were available. Subgroup discrimination analyses by sex, age, and race/ethnicity subgroup were conducted without survey weighting. For the combined prediabetes/diabetes endpoints, subgroup referral rates and sensitivity were evaluated using the referral thresholds corresponding to the overall cohort-wide capacity instead of independently selecting thresholds within each subgroup. Additional details are provided in S1 Appendix, and subgroup-specific results are provided in S2 Data.

## Reporting, ethics, and reproducibility

Reporting follows TRIPOD+AI [28] and STROBE; completed checklists are supplied separately. No protocol was prepared and the study was not registered.

## Ethics statement

This study used used public, deidentified national health survey data. NHANES and PNS obtained informed consent and ethics approval [29, 30]. KNHANES obtained informed consent; its 2013– 2014 surveys received ethics approval, and review of its 2015 survey was waived [31]. No separate institutional review or exemption determination was obtained for this secondary analysis. Source approvals are listed in S1 Appendix.

## Manuscript and figure preparation

OpenAI Codex assisted with manuscript editing, analysis code, and figures. Both authors reviewed all code and results. Code outputs were checked against the reported estimates and figure source data; a separate implementation reproduced the principal AUC, Brier, and referral results. The authors take responsibility for the validity and accuracy of the work.

## Funding

This study received no funding.

## Acknowledgments

The authors thank Gabriela Gomez and Dr. Sandra C. Fuchs for helpful feedback.

## Author Contributions

Conceptualization, methodology, software, formal analysis, visualization, and writing of the original draft was done by Arthur Moreira Costa. Investigation, data curation, and review and editing of the manuscript was done by Arthur Moreira Costa and Iris Badezet-Delory.

## Competing Interests

A.M.C. is CEO and a shareholder of Oxum Glycosciences. A.M.C. and I.B.D. are inventors on a provisional patent application related to the methods described in this manuscript. The authors declare no other competing interests.

## Data and Code Availability

The data analyzed in this study are available from the respective national survey providers. NHANES data are public (https://www.cdc.gov/nchs/nhanes/). KNHANES microdata require free registration (https://knhanes.kdca.go.kr/). PNS 2013 and 2019 microdata are public through IBGE (https://www.ibge.gov.br/estatisticas/sociais/saude/9160-pesquisa-nacional-de-saude.html). S2 Data contains aggregate results and input hashes. S3 Code provides data acquisition and reconstruction instructions, pinned dependencies, analysis scripts, model parameters, a portable scorer, and figure code. The original code is released under the MIT license. Source microdata are not redistributed.

## Patient and Public Involvement

Patients and the public were not involved in this study.

## Abbreviations

AUC, area under the receiver operating characteristic curve;

CKD, chronic kidney disease;

COPD, chronic obstructive pulmonary disease;

ECE, expected calibration error;

KNHANES, Korea National Health and Nutrition Examination Survey;

NHANES, National Health and Nutrition Examination Survey;

NPV, negative predictive value;

PPV, positive predictive value;

TRIPOD+AI, Transparent Reporting of a multivariable prediction model for Individual Prognosis Or Diagnosis plus Artificial Intelligence.

## Supporting Information

S1 Appendix. Supplementary methods, five figures, and ten tables.

S2 Data. Aggregate results and source manifests.

S3 Code. Data reconstruction, analysis and figure scripts, saved model, and portable scorer.

## Notes

### Author Declarations

This study used used public, deidentified national health survey data. NHANES and PNS obtained informed consent and ethics approval [29, 30]. KNHANES obtained informed consent; its 2013–2014 surveys received ethics approval, and review of its 2015 survey was waived [31]. No separate institutional review or exemption determination was obtained for this secondary analysis. Source approvals are listed in S1 Appendix.

